# Predicting Post-Stroke Cognition: Factor Analysis of Social Determinants of Health in Stroke Survivors and Caregivers

**DOI:** 10.64898/2026.12.01.26369451

**Authors:** Jason A. Blake, Suzanne E. Judd, Amy J. Knight, Burel R. Goodin, Michael Crowe, J. David Rhodes, Olivio J. Clay

## Abstract

**Background:** An individual’s social determinants of health (SDoH), or the features of their lived environment, have implications for their health outcomes. The aim of this study was to assess the relationship between the SDoH of stroke survivor and caregiver dyads and post-stroke cognition.

**Methods:** Participants included stroke survivor and caregiver dyads from the REGARDS-CARES national cohort study (*n* = 154). This investigation included SDoH variables in an exploratory factor analysis (EFA) to generate factor composites. These composites were then used to predict performance on cognitive measures in the stroke survivors, and models were adjusted for stroke severity, pre-stroke cognition, and demographic variables. Post-stroke cognition was measured using a computer-assisted telephone assessment administered biennially. SDoH variables included in the EFA were caregiver social network measures, stroke survivor socioeconomic variables, and education levels from both the caregivers and stroke survivors.

**Results:** The mean age of the stroke survivors was 75.6 years, 38% were Black/African American adults, 54% were women, and 84% suffered an ischemic stroke. The EFA generated factors congruent with SDoH domains described in Healthy People 2030, specifically stroke survivor neighborhood and built environment, caregiver social and community context, and a combined factor of dyad educational attainment and economic stability. Of the retained SDoH factors, higher scores in the caregiver Social Support Appraisal factor significantly predicted better post-stroke cognition (b=0.173 [95% CI, 0.02–0.32]; P=0.023).

**Conclusions:** By identifying multiple SDoH factors and their relationship with post-stroke cognition, these findings emphasize the importance of including caregivers in interventions targeting both stroke survivors and older adults with cerebrovascular risk factors.

## INTRODUCTION

Stroke and post-stroke cognitive impairment consistently rank among the top causes of mortality and long-term disability worldwide.^1,2^ Other than features of the stroke itself, such as location, severity, and incidence, there are additional risk factors that are found to predict severity of post-stroke impairment and prevalence of post-stroke dementia in survivors.^3,4^ While some of these risk factors are not modifiable, there are external risk factors that can be targeted and addressed in at-risk populations.^4^ These typically include characteristics of an individual’s lived environment, such as educational attainment and socioeconomic status.^4,5^

The features of an individual’s lived environment are known as social determinants of health (SDoH). SDoH are the characteristics of the places where people live, play, and work. SDoH can have downstream effects on the health and well-being of individuals and, when conditions are poor, can put individuals at higher risk for negative outcomes.^6^ As identified by the Healthy People 2030 initiative, SDoH include five domains of complex challenges that most often impact health and illness. These domains include economic stability, education access and quality, health care access and quality, neighborhood and built environment, and social or community context.^7^ In 2026, the American Heart Association (AHA) published a scientific statement describing how social and environmental determinants of health influence functional outcomes after stroke and outlining strategies to reduce inequities in stroke recovery.^8^ The statement recommends identifying upstream social factors, leveraging impactful policies, and applying implementation science frameworks, and it calls for further research on the role of cultural considerations in stroke recovery, the interaction of social and environmental determinants with biological factors, and effective ways to address these determinants across different environments.^8^

Previous studies that have used participants from the Reasons for Geographic and Racial Differences in Stroke (REGARDS) project have observed a connection between SDoH factors and a higher incidence of stroke^9^ and with greater cognitive decline among stroke survivors.^10^ A study of the Advanced Cognitive Training for Independent and Vital Elderly (ACTIVE) cognitive training trial emphasized the significant associations between higher SDoH domain scores and better cognitive functioning, as well as improved quality of life in a sample of 2,505 community-dwelling older adults with no clinical presence of cognitive impairment.^11^ The findings of this study highlight the importance of SDoH in influencing health outcomes, particularly in the domain of access to and quality of healthcare across all examined outcomes.

Due to the nature of stroke and the amount of care typically required, both stroke survivors and their caregivers suffer from worse overall health outcomes when they are already negatively impacted by the consequences of SDoH.^12–14^ While some of the previous stroke outcome studies have aimed to measure the impact of SDoH on the stroke survivor, no studies at this time have analyzed how SDoH that impact both the stroke survivor and their caregiver can be associated with the cognition of the stroke survivor. An ancillary study to REGARDS, the Caring for Adults Recovering from the Effects of Stroke (CARES) study collected data from stroke survivor and caregiver dyads to better understand how the caregiving process can impact the stroke survivors, and vice versa. A recent analysis of the CARES dataset found a correlation between decreased caregiver strain and increased caregiver leisure time satisfaction with higher post-stroke cognitive scores, after controlling for severity of the stroke and other demographic factors.^15^ Another study, published in 2019, utilized CARES participant data to demonstrate an association between neighborhood socioeconomic status (nSES) and post-stroke physical health-related quality of life.^16^ This study concluded that stroke survivors with a higher neighborhood SES also had higher physical health-related quality of life up to 36 months following their stroke.

Research on the impact of SDoH on post-stroke cognition has become a growing topic in predicting post-stroke recovery.^5^ However, this research typically does not include SDoH factors that affect the health outcomes of stroke survivors as well as their caregivers. Due to the high prevalence of poor insight in stroke survivors and the direct involvement of the caregivers in managing their well-being, such as arranging medications, doctor’s appointments, meals, etc., caregivers are an essential part of the healthcare and recovery of stroke survivors.^17^ In this analysis, an exploratory factor analysis (EFA) was conducted using principal components extraction with varimax rotation utilizing SDoH variables collected from the stroke survivors and their caregivers. Factor scores from the EFA were then used as predictors of cognition in a multiple regression analysis. It was hypothesized that the included variables would load onto factors consistent with SDoH domains previously outlined by Healthy People 2030. It was also hypothesized that the retained factor scores that indicate better SDoH domain scores would be associated with higher cognitive scores in the stroke survivors. The goal of this analysis is to determine if the inclusion of SDoH factors that include both stroke survivors and their caregivers can inform prediction of cognitive outcomes in stroke survivors.

## METHODS

### Participants

Participants were recruited from the REGARDS study, an ongoing national epidemiologic cohort study focusing on stroke incidence and mortality. The REGARDS study enrolled and obtained informed consent from 30,239 individuals between 2003 and 2007.^18^ Participants aged 45 years or older were recruited, with an emphasis on sampling participants from US regions with the highest incidence of stroke. Thirty percent of REGARDS participants were recruited from the Stroke Belt (Southeastern U.S. states), 20% from the Stroke Buckle (the coastal plain region of North Carolina, South Carolina, and Georgia), and the rest from other parts of the continental U.S. The study ensured approximately equal representation of White and Black individuals and a nearly equal gender distribution within each race-region group. Once enrolled, informed consent was collected from all REGARDS participants, who were then contacted via telephone and administered biennial computer-assisted cognitive testing to measure several cognitive domains such as memory and verbal fluency/executive functioning. The methodologies for participant sampling, recruitment, and data collection in the REGARDS study have been described further in prior studies.^18,19^ Due to the sensitive nature of the data collected for this study, requests to access the dataset from qualified researchers trained in human subject confidentiality protocols may be sent to the REGARDS Executive Committee at.

#### CARES Enrollment

REGARDS participants who were stroke-free at enrollment and later self-reported a stroke after being enrolled in the REGARDS project were then recruited to participate in the ancillary project CARES from 2005 to 2016. Eligibility for the CARES study required stroke survivors to meet the following criteria: (1) living in the community 9 months poststroke (excluding those in nursing homes or other institutional settings); (2) having a family member or close friend serving as an informal caregiver; and (3) obtaining informed consent for participation from the caregiver.

After enrolling in the CARES study and obtaining informed consent, each stroke survivor and their caregiver participated in the initial baseline CARES interview approximately nine months post-stroke.^20,21^ These interviews were conducted via telephone by trained research staff while participants were at home. The survivors’ medical records were reviewed independently by at least two trained physician adjudicators, including a neurologist specializing in stroke. These adjudicators gathered modified Rankin Scale (mRS) scores at hospital discharge, confirmed the occurrence of a stroke, and identified the type of stroke (ischemic or hemorrhagic) when available. Roth et al. (2011)^21^ provide a detailed overview of the procedures employed in the CARES study. REGARDS, CARES, and this analysis were reviewed and approved by the Institutional Review Boards of the University of Alabama at Birmingham and each participating institution.

#### Demographics

Demographic information was collected from both the stroke survivors and their caregivers during the initial CARES interview, including race, age, and education. Caregivers self-reported their relationship to the stroke survivor, residential status, and, if they did not live with them, their distance from the stroke survivor. Gender (men or women) and marital status (married or unmarried) were self-reported and treated as dichotomous variables.

### Measures

#### Social Determinants of Health

Caregivers were selected to report social and community measures due to several factors, including poor insight in stroke survivors into their own impairment, the close involvement of caregivers in the care of the stroke survivor, and a gap in the literature in understanding how caregiver SDoH variables can predict stroke outcomes. Any variables that were reported by the stroke survivors, and not the caregivers, are indicated below. Stroke survivor insurance was collected via hospital record abstraction at the time of stroke. Participants were coded to indicate if they currently had private insurance (e.g., Blue Cross Blue Shield) or did not have private insurance. Caregiver education (in years) and stroke survivor education were collected through self-report and utilized individually to determine lifetime educational access. Stroke survivor household income was collected through self-report. These responses were coded into ordinal categories of <$5K, $5K-$10K, $10K-$15K, $15K-$20K, $20K-$25K, $25K-$35K, $35K-$50K, $50K-$75K, $75K-$150K, and >$150K.

##### Social Support Survey

Social and community context SDoH risk factors were collected in the CARES interview through an 18-item survey of caregiver-reported social support, including 14 support items and 4 negative interaction items.^22,23^ This scale examined received support in the dimensions of instrumental (tangible) support (3-12), informational (advice) support (4-16), and emotional support (4-16) received in the past month. Higher scores on these measures indicate higher amounts of support in the relevant areas of social support. These measures were summed to indicate the total amount of social support that each caregiver receives. The caregivers also reported their satisfaction with social support for each of the support domains, to create a total satisfaction support metric. Scores ranged from three to twelve, with higher scores on this measure indicating higher satisfaction with the caregiver’s received social support. Finally, caregivers reported the number of negative interactions that occurred in their social network over the past month. Negative interactions included the number of times somebody in their social network made demands, was critical, pried into their affairs, and took advantage of them. Higher scores indicate a higher frequency of negative interactions (4-16), and scores were reverse scored prior to analysis.

##### Social Network Scale

An additional measure of the size of the caregiver’s social network was collected to provide a quantitative insight into the overall robustness of the caregiver’s social network. This measure, using eight items from the original Lubben’s Social Network Scale (LSNS),^24^ collected information from the caregivers on their network of close friends and relatives. An abbreviated 6-item version of the LSNS has shown good internal consistency (α = 0.83).^25^ Caregivers reported the total number of relatives that they “see or hear from at least once a month” (0 = zero, 1 = one, 2 = two, 3 = three or four, 4 = five to eight, 5 = nine or more), how many relatives they consider “close” (0-5), and how often they see or hear from the relative that they are closest to, other than the stroke survivor (0 = less than monthly, 1 = monthly, 2 = a few times a month, 3 = weekly, 4 = a few times a week, 5 = daily). These questions are then repeated to collect information on self-reported number of friends that they consider “close”, not including relatives (0-5), how many of these close friends that they see or hear from at least once a month (0-5), and how often they see or hear from the friend that they have the most contact with (0-5). Finally, the caregivers are asked how often they have somebody that they can talk to when they have an important decision to make (0 = never, 1 = seldom, 2 = sometimes, 3 = often, 4 = very often, 5 = always) and how often they are asked for advice when other people have an important decision to make (0-5). Scores are summed to create a total social network metric. These scores can range from 0 to 40, with higher scores indicating better social networks.

##### Neighborhood SES

Census data access was not available for the caregivers in this study; therefore, the following variables were only collected for the stroke survivors. A measure of neighborhood SES (nSES) was created by a previous REGARDS study conducted by Howard et al. (2016)^26^. This study created an index of nSES at both the census tract and block level using six census variables from the 2013 American Community Survey including: log of median household income, log of median value of owner-occupied housing units, proportion of households receiving interest, dividend, or net rental income, proportion of adults aged ≥25 years with a high school diploma, proportion of college-educated adults aged ≥25 years, and proportion of people employed in executive, managerial, or professional occupations. This variable is a standard score according to the US nSES distribution and normed to z-scores using the REGARDS sample, with higher scores indicating higher nSES.

##### Neighborhood Disadvantage

An index of neighborhood disadvantage, the neighborhood deprivation index (NDI), was created in a previous REGARDS study for all participants using census tract data linked to each participant’s baseline residential address.^27^ In this analysis, NDI values were derived from the 2010 American Community Survey 5-year estimates. The NDI measure was calculated as the sum of the z-scores of six census variables: percent of the population that was unemployed; the percent with less than a high school education; the percent of households with annual income less than $30,000; the percent of households receiving public assistance; the percent of the population living below the poverty line; and the percentage of households without a car. This composite score is scaled to a range of 0 to 100, then normed to z-scores using a normative sample, with higher values indicating greater neighborhood disadvantage. This index was reverse scored prior to the analysis. The method for generating the NDI variable is described further by Malla et al. (2024)^27^.

#### Stroke Severity

Severity of stroke was assessed via mRS scores collected from hospital medical record abstraction at time of hospitalization discharge. The mRS assesses the degree of functional disability or dependence in daily activities following a stroke or neurological injury. Possible scores range from zero, indicating no symptoms, to six, representing death.^28^

#### Cognitive Assessment

The cognitive assessment utilized is a brief, computer-assisted telephone battery that was administered biennially to each participant in the REGARDS study. This battery comprises several tests that have been validated for reliable use through telephone interviews.^29^ These assessments were combined to evaluate the cognitive domains of memory and verbal fluency/executive functioning: a) Word List Learning (WLL) and Delayed Recall (WLDR) from the Consortium to Establish a Registry for Alzheimer’s Disease (CERAD) battery;^30^ b) Animal (Semantic) Fluency; c) Letter-F (Phonemic) Fluency; and d) Registration, recall, and orientation components from the Montreal Cognitive Assessment (MoCA)^31^ included in the National Institute of Neurological Disorders and Stroke – Canadian Stroke Network Vascular Cognitive Impairment Harmonization Standards (NINDS-CSN) five-minute battery.^32^ Raw scores from each assessment were sample-normed and converted to z-scores based on participants’ age and gender. The composite score, calculated as the combined average of the z-scores for each assessment, served as the outcome variable. Detailed information on this battery is available in a prior REGARDS manuscript by Wadley et al. (2015)^33^, including the score ranges for each assessment included in the cognitive battery.

### Statistical Analysis

The data analyses were performed using SAS Studio^©^ 3.81 on SAS 9.4 (SAS Institute, Cary NC). Prior to the factor analysis, imputation of data was done with maximum likelihood procedures. Measures where a higher number indicated worse SDoH outcomes were reverse scored, so that higher scores represented better performance across measures (e.g., number of negative interactions).

In the initial phase of this analysis, an EFA using principal components extraction was conducted on the 11 SDoH variables identified above. Eigenvalues greater than one and scree plot interpretation were used to determine the optimal number of factors to retain from the EFA. Measures that loaded 0.45 or higher were considered strongly loaded.^34^ A varimax rotation was utilized in this analysis to produce distinct, non-correlated, orthogonal factors.^34^ Factor scores were then generated from the retained factors.

The second phase of this analysis examined the relationship between the identified factors and the overall composite scores in a multiple linear regression analysis. Post-stroke cognitive scores included the z-transformed overall composite scores of the first cognitive assessment to be administered after the participant’s stroke. In addition to the retained SDoH factor scores, this regression analysis included the covariates of stroke severity at discharge, the baseline (pre-stroke) cognitive functioning, geographic region, time since stroke (years), and the demographic variables of the stroke survivor (race, gender, and age). Geographic region for each stroke survivor was identified as either being located within the “Stroke Belt,” the “Stroke Buckle,” or “Non-Belt.” P<0.05 was considered statistically significant. Race and gender were included as covariates; analyses stratified by sex or race were not conducted given the sample size. Author J.A.B. had full access to all the data in the study and takes responsibility for its integrity and the data analysis.

## RESULTS

### Participant Characteristics

The CARES study recruited approximately 360 REGARDS participants who reported recently suffering their first stroke. Figure 1 outlines the criteria for excluding selected CARES participants, including: 1) caregiver could not be enrolled (n=31); 2) no acute measure of stroke severity (n=78); 3) missing pre-stroke baseline assessment (n=42); 4) missing cognitive assessment within five years of stroke (n=55). The final sample for this analysis consisted of 154 stroke survivor and caregiver dyads that met inclusion criteria.

**FIGURE 1.**
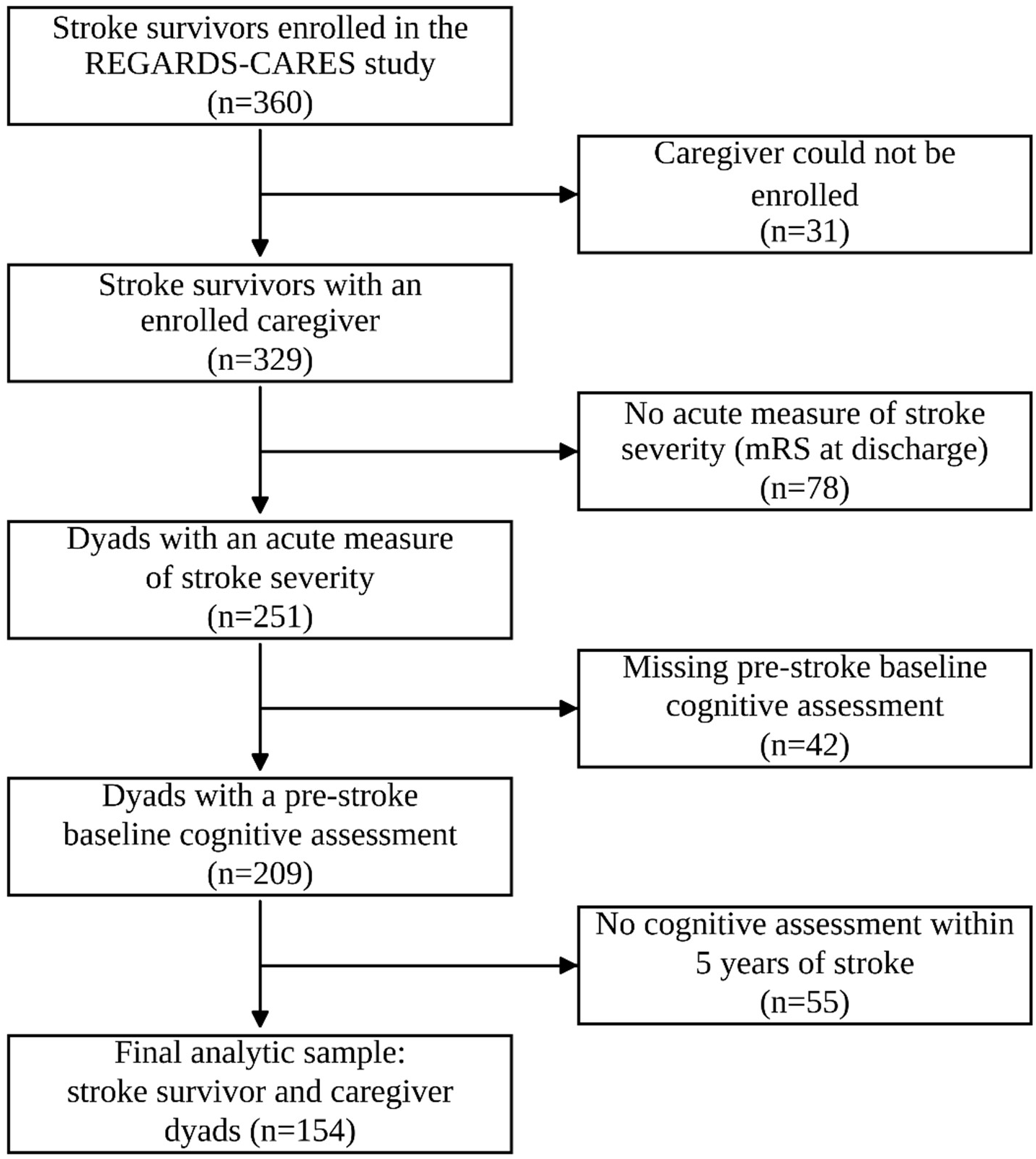
Stratification of stroke survivor and caregiver dyads for CARES study analysis.

The mean time after stroke for each participant’s cognitive assessment was 1.28 years (*SD*=0.93). For the caregivers, 73 (47%) were identified as the spouse or partner of the stroke survivor, 44 (29%) were daughters and 15 (10%) were sons of the stroke survivor. Of the 154 caregivers, 84 (55%) reported living with the stroke survivor. Of the 70 caregivers that reported not living with their care recipient, 46 (66%) lived within 10 miles, 12 (17%) lived between 10 and 20 miles away, and 12 (17%) lived more than 20 miles away from the stroke survivor.

Descriptive statistics on the demographics of the participant dyads are reported in **Table 1**; means and standard deviations are included for continuous measures and percentages for categorical variables.

**Table 1.** Participant Baseline Characteristics.

| **Stroke Survivor Demographics** | **Participants N=154** | **Caregiver Demographics** | **Caregivers N=154** |
|---|---|---|---|
| Age, *M* (*SD*) | 75.59 (7.30) | Age, *M* (*SD*) | 61.91 (13.30) |
| Education (years), *M* (*SD*) | 13.55 (2.16) | Education (years), *M* (*SD*) | 14.46 (2.74) |
| Gender, *n*, (%) |  | Gender, *n*, (%) |  |
| Women | 83 (54%) | Women | 119 (77%) |
| Race, *n*, (%) |  | Race, *n*, (%) |  |
| Black/AA | 59 (38%) | Black/AA | 58 (37%) |
| White | 95 (62%) | White | 95 (62%) |
| Other | 0 (0%) | Other | 1 (1%) |
| mRS at discharge, *M* (*SD*) | 1.80 (1.34) | Relationship to Stroke Survivor, *n*, (%) |  |
| Stroke Type, *n*, (%) |  | Spouse or Partner | 73 (47%) |
| Ischemic | 130 (84.4%) | Daughter | 44 (29%) |
| Hemorrhagic | 12 (7.8%) | Son | 15 (10%) |
| Not Specified | 12 (7.8%) | Daughter-in-law | 2 (1%) |
| Region, *n*, (%) |  | Sibling | 8 (5%) |
| Stroke Belt | 63 (41%) | Grandchild | 4 (3%) |
| Stroke Buckle | 30 (19%) | Other Relative or Friend | 8 (5%) |
| Non-Belt | 61 (40%) |  |  |
|  |  | Social Support Measures, *M* (*SD*) |  |
| Private Insurance, *n*, (%) | 79 (51%) | Total Social Support | 23.30 (6.04) |
| Yearly Income, *n*, (%) |  | Social Support Satisfaction | 11.05 (1.60) |
| <\$20,000 | 28 (18%) | Social Network Size | 27.00 (6.12) |
| \$20,000-\$34,999 | 49 (32%) |  |  |
| \$35,000-\$74,999 | 46 (30%) |  |  |
| >\$75,000 | 17 (11%) |  |  |
| Refused to answer | 14 (9%) |  |  |
| NDI, *M* (*SD*) | −1.62 (4.96) |  |  |
| nSES - Tract Level, *M* (*SD*) | −0.42 (4.95) |  |  |
| nSES - Block Level, *M* (*SD*) | −0.46 (5.01) |  |  |

*AA indicates African American; M, mean; mRS, modified Rankin Scale; NDI, neighborhood deprivation index; nSES, neighborhood socioeconomic status score; and SD, standard deviation.*
*Note: NDI and nSES were calculated as z-scores using the REGARDS normative sample.*

#### Factor Analysis

Prior to conducting the EFA, Bartlett’s Test of Sphericity was calculated on the included SDoH variables with a 14:1 ratio of participants to variables. The test indicated a significant result (χ^2^(55)=748.4; P<0.001), suggesting that the correlation matrix was suitable for a factor analysis. The EFA, which included all SDoH variables, was then performed to generate uncorrelated orthogonal factor scores using a varimax rotation. Following the extraction, four factors were retained. Loadings for the four SDoH factors are reported in **Table 2**. The retained factors accounted for 69% of the variability among the 11 included variables.

**Table 2.** Factor Loadings with Varimax Rotation.

| **Factors (% of variance explained):** | **Neighborhood and Built Environment (27%)** | **Social Support Appraisal (15%)** | **Education & Economic Stability (15%)** | **Social Context & Health Care Quality (12%)** |
|---|---|---|---|---|
| *Caregiver variables* |  |  |  |  |
| Amount of Social Support Received | −0.18 | −0.08 | 0.10 | **0.75** |
| Social Support Satisfaction Measures | 0.08 | **0.84** | 0.11 | 0.10 |
| Negative Interactions* | 0.12 | **0.81** | −0.10 | −0.16 |
| Size of Social Network | −0.18 | **0.49** | 0.18 | **0.52** |
| Education (years) | 0.04 | −0.12 | **0.78** | 0.07 |
| *Stroke survivor variables* |  |  |  |  |
| Private insurance | 0.19 | 0.01 | −0.16 | **0.68** |
| Education (years) | 0.26 | 0.07 | **0.70** | −0.04 |
| Income | 0.39 | 0.22 | **0.58** | −0.05 |
| nSES at census tract level | **0.95** | 0.05 | 0.16 | −0.03 |
| nSES at census block level | **0.90** | 0.04 | 0.23 | −0.02 |
| NDI* | **0.92** | 0.09 | 0.17 | −0.02 |

*NDI indicates neighborhood deprivation index; and nSES, neighborhood socioeconomic status score.*
*Note: NDI and nSES were calculated as z-scores using the REGARDS normative sample.*
*\*Indicates a measure was reverse scored prior to the factor analysis. Bold values indicate loadings ≥0.45.*

The Neighborhood and Built Environment factor included measures that loaded for neighborhood SES at the block and tract level and NDI. This factor accounted for 27% of the variance among all variables. The Social Support Appraisal factor consisted of measures including the caregiver’s social support satisfaction, reported negative interactions, and social network size. This factor accounted for 15% of the variance among all variables. The Education & Economic Stability factor consisted of caregiver and stroke survivor levels of education and stroke survivor income. This factor accounted for 15% of the variance among all variables. The Social Context & Health Care Quality factor consisted of caregiver total social support received, caregiver social network size, and stroke survivor private insurance or other (i.e., Medicaid or Medicare only). This factor accounted for 12% of the variance among all variables. Factor scores that were generated from the factor analysis were then used as independent variables in a subsequent multiple linear regression model as predictors of post-stroke cognition.

#### Regression Analysis

Multiple linear regression was used to measure the association between each SDoH factor and post-stroke cognitive assessment scores. As expected, the participants with higher levels of pre-stroke cognitive functioning (b=0.510 [95% CI, 0.32–0.70]; P<0.001) and less severe strokes (b=−0.168 [95% CI, −0.28 to −0.06]; P=0.003) were independent predictors of better post-stroke cognition. Of the four factors, higher scores on the Social Support Appraisal factor had significant association with better cognitive scores post-stroke (b=0.173 [95% CI, 0.02–0.32]; P=0.023). No other factor scores or covariates, including race and gender, were significant predictors in this analysis. **Table 3** outlines the findings of each factor score in the regression model.

**Table 3.** Multiple Linear Regression Model for Independent Predictors of Post-Stroke Cognition.

| **Main Effect** | **Estimate (95% CI)** | **SE** | **t** | **P value** |
|---|---|---|---|---|
| Factor 1: Neighborhood and Built Environment | 0.033 (−0.14 to 0.21) | 0.087 | 0.38 | 0.708 |
| Factor 2: Social Support Appraisal | 0.173 (0.02 to 0.32) | 0.075 | 2.31 | 0.023 |
| Factor 3: Education & Economic Stability | 0.146 (−0.01 to 0.31) | 0.081 | 1.80 | 0.075 |
| Factor 4: Social Context & Health Care Quality | −0.121 (−0.27 to 0.02) | 0.073 | −1.65 | 0.100 |

*This regression model included the stroke survivor covariates of baseline cognition, initial stroke severity, time since stroke (years), geographic region, age, gender, and race. SE indicates standard error.*

## DISCUSSION

The results of this analysis demonstrated that data collected from the REGARDS-CARES study can be used to evaluate SDoH domains presented in Healthy People 2030, and composites can predict performance on cognitive measures post-stroke. The REGARDS study intentionally oversampled Black/African American individuals in regions with a high incidence of stroke (i.e., the Stroke Belt and Stroke Buckle).^18^ The EFA generated factors consistent with several of the SDoH domains, such as the stroke survivor’s Neighborhood and Built Environment, caregiver Social/Community Context, and dyad Educational Attainment & Economic Stability. The regression analysis also demonstrated that caregiver reports of higher-quality social support predicted better cognition in stroke survivors in this sample of stroke survivor and caregiver dyads. This analysis also included covariates such as stroke severity, pre-stroke cognition, and amount of time since stroke of each assessment.

The finding that caregiver satisfaction with social support significantly predicted post-stroke cognition, while other factors did not, offers insight into how stroke recovery might be associated with the social support quality of the caregivers. This aligns with existing literature that emphasizes the importance of a supportive environment in mitigating the barriers to recovery in stroke survivors.^35–37^ However, the relationship between social support and stroke recovery has been inconsistent across studies, which may reflect differences in how social support is defined and measured.^8^ For example, a recent prospective study found that stroke survivors’ self-reported social support during acute hospitalization was not associated with cognitive impairment three months after stroke once depressive symptoms and self-perceived burden were accounted for.^38^ In contrast, the current study measured caregivers’ appraisal of their own social support approximately nine months after stroke, which may capture a different aspect of the support environment than survivor-reported support in the acute phase. The Social Context & Health Care Quality factor, which was defined most strongly by the amount of support caregivers received, was not significantly associated with post-stroke cognition. Social network size loaded similarly on this factor and on the Social Support Appraisal factor (0.52 and 0.49, respectively), suggesting that network size relates to both the quantity and the perceived quality of a caregiver’s support. Together, these findings emphasize the importance of a caregiver’s satisfaction with the social support that they receive, rather than the amount of support or the size of their social network alone.^8,39,40^ The amount of support received may also partly reflect greater care needs, as caregivers of more impaired stroke survivors may require and receive more assistance, which could obscure an association between support quantity and cognition. While stroke severity at the time of hospitalization was included as a covariate, it is still possible that caregivers who endorsed receiving higher quality social support are also caring for stroke survivors who are more functionally, cognitively, and physically impaired.

The significance of caregiver-related factors over factors specifically related to the stroke survivor, such as nSES and NDI, was unexpected. In this sample, individual-level social support mechanisms were associated with stroke survivor cognition, while the survivor’s neighborhood socioeconomic factors were not. This is consistent with prior work showing that caregivers’ perceived support from their own social ties predicts the subsequent health of the person they care for.^36^ While understanding socioeconomic factors is important for improving overall health,^16,41^ including stroke incidence,^9^ the relationship between improved caregiver support and better cognitive recovery in stroke survivors is poorly understood.

An important consideration in interpreting these findings is the close relationship between the SDoH of caregivers and stroke survivors. In this study, a substantial proportion of caregivers are either spouses/partners or children of the stroke survivors and most of the caregivers either co-reside with the stroke survivor or live in proximity. The relationships in this sample suggest that caregivers and stroke survivors are likely to share similar socioeconomic environments. These results suggest that caregiver SDoH may serve as approximate proxies for those of the stroke survivor, especially when considering factors such as neighborhood SES and social support networks that would likely be shared by individuals who live in or were raised in the same neighborhood environment. These results suggest that caregivers and care recipients are likely more intertwined than previously understood, and that the efficacy of interventions and policy aimed at improving the social and economic conditions of stroke survivors would be compounded by simultaneously addressing the caregivers.^42^ As discussed in a previous REGARDS study, caregiver report is a useful metric for better understanding the level of independence and cognitive functioning in the stroke survivor.^43^ Physicians who collect and integrate both patient and caregiver SDoH information, including social support, can provide higher quality treatment plans to improve outcomes in their stroke patients.

### Strengths & Limitations

One strength of this analysis is the inclusion of pre-stroke cognitive assessments and a repeat assessment post-stroke, allowing for a direct comparison of the two timepoints. Another strength is the availability and inclusion of demographic variables, geographic region, post-stroke severity, and time after stroke of each assessment as covariates that ensure a rigorous control for potential confounding variables. As opposed to studies that typically rely on self-report or informant-report, the current study utilized a rigorous adjudication process to determine stroke status through a meticulous review process of medical records conducted by a panel of medically trained reviewers. The inclusion of a community-based sample enhances the generalizability of the findings due to its diversity and sample size. A limitation of this analysis is the reliance on secondary data, as the original study was not designed to address the research questions posed here. An additional limitation of this study is that the original REGARDS-CARES study utilized purely observational methods, therefore the conclusions drawn from this analysis are correlative and cannot establish causation.

### Conclusion

The results of this analysis support findings that improvements to the quality and satisfaction of the dyad’s social support could bolster the caregiver’s capacity to provide effective support while also enhancing the stroke survivor’s social interactions.^44^ Future research and clinical interventions aimed at this population should include integrated, community-based support systems that address the needs of the dyads as a whole in order to improve recovery quality and overall well-being.^42^ Follow-up studies on this population will examine the relationship between stroke caregivers and stroke survivor cognition in a larger, more diverse sample of stroke survivors over time.

## Data Availability

REGARDS has policies and procedures currently in place to permit access to study data for manuscripts through a review and approval process under the governance of the REGARDS Executive Committee. The corresponding author does not determine how to make the data in this manuscript available. Please contact to inquire and request access to the data referred to in the manuscript.

## Acknowledgments

The authors thank the other investigators, the staff, and the participants of the REGARDS study for their valuable contributions. A full list of participating REGARDS investigators and institutions can be found at: https://www.uab.edu/soph/regardsstudy/.

## Author Contributions

O.J.C. assisted with the design and implementation of the original CARES experiment. J.A.B. conceptualized this manuscript, performed the data analysis, interpreted the data, and authored each section. Analysis was assisted primarily by S.E.J. & O.J.C. All additional authors provided supporting conceptualization and manuscript revisions. A portion of the findings was presented as a poster at INS 2025.

## Sources of Funding

The REGARDS research project is supported by cooperative agreement U01 NS041588 co-funded by the National Institute of Neurological Disorders and Stroke (NINDS) and the National Institute on Aging (NIA), NIH, Department of Health and Human Services. The content is solely the responsibility of the authors and does not necessarily represent the official views of the NINDS or the NIA. Representatives of the NINDS were involved in the review of the manuscript but were not directly involved in the collection, management, analysis, or interpretation of the data. Funding for the initial CARES ancillary study was provided by an investigator-initiated grant (R01 NS045789, David Roth, PhD, PI) and by a cooperative agreement (U01 NS041588) from the NINDS and the NIA, National Institutes of Health, Department of Health and Human Services. Representatives from the above funding sources did not have any role in the design and conduct of the study, the collection, management, analysis, and interpretation of the data, or the preparation or approval of the manuscript. There was no external funding for the analysis of this manuscript.

## Disclosures

None.

## Non-standard Abbreviations and Acronyms

CARES: Caring for Adults Recovering from the Effects of Stroke
CERAD: Consortium to Establish a Registry for Alzheimer’s Disease
EFA: exploratory factor analysis
LSNS: Lubben’s Social Network Scale
MoCA: Montreal Cognitive Assessment
mRS: modified Rankin Scale
NDI: neighborhood deprivation index
NINDS: National Institute of Neurological Disorders and Stroke
nSES: neighborhood socioeconomic status
REGARDS: REasons for Geographic and Racial Differences in Stroke
SDoH: social determinants of health
SES: socioeconomic status
WLDR: word list delayed recall
WLL: word list learning

## Notes

### Competing Interest Statement

The authors have declared no competing interest.

### Clinical Trial

NA

### Author Declarations

REGARDS, CARES, and this analysis were reviewed and approved by the Institutional Review Boards of the University of Alabama at Birmingham (IRB-300009166) and each participating institution.

